# SARS-CoV-2 Intrahost Variation Reveals Complex Evolutionary Dynamics

**DOI:** 10.64898/2026.12.29.26370647

**Authors:** Thamali M Adhikari, Zachary Leclaire, Kim El-Haddad, Zheng Jin Tu, Yu-Wei Cheng, Brian P. Rubin, Frank P. Esper, Jing Li

## Abstract

The extensive and high-resolution genomic data collected for SARS-CoV-2 throughout the pandemic present an unprecedented opportunity to study viral evolution, enabling researchers to investigate key questions related to viral mutations such as variant distribution, within-host diversity, substitution rate, and natural selection. In this study, by leveraging two high quality datasets, we conducted a comprehensive investigation on various patterns and properties of intrahost single nucleotide variants (iSNVs). We observed uneven distributions of iSNVs and variant sites across different genes and different codon positions. Mutational spectrum analysis indicated that both positive selection and purifying selection might occur simultaneously, but act on different types of mutations. Patients with prolonged infection had enriched iSNVs with low variant allele frequencies, which led to increased genetic diversity. Our data also showed that the virus underwent elevated intrahost substitutions, followed by strong purifying selection. The insights gained from our study can be instrumental in comprehending mutational dynamics in studying future emerging pathogens.

## 1 Introduction

The COVID-19 pandemic, caused by the SARS-CoV-2 virus, is one of the most severe pandemics in recent history. Unlike any previous pandemics, an unprecedented volume of data was collected in real time by researchers worldwide as the pandemic unfolded. In particular, SARS-CoV-2 has become the most sequenced pathogen in history, with more individual genomes generated than for any other species or virus. Since January 2020, over 16 million viral genome sequences from human COVID-19 cases across more than 200 countries and territories have been submitted to the GISAID database [1], representing thousands of unique lineages [2, 3]. This vast amount of genomic data has not only been invaluable during the pandemic for tracking the virus, developing diagnostic tools, and informing vaccine strategies, but also forms a priceless dataset for studying viral evolution. Insights gained from these studies can provide crucial guidance for preparing for and combating future pandemics.

Among the various types of data available, genomic variants are particularly significant for understanding the origin, evolution, and functional impact of the virus [4]. Common variant types include substitutions, deletions, and insertions, with single nucleotide variants (SNVs), *i.e.*, single-base substitutions, being the most prevalent. Most SNVs arising within individual hosts will be removed by purifying selection or lost due to transmission bottlenecks [5]. However, high-depth sequencing data enables researchers to identify these intrahost single nucleotide variants (iSNVs), which provide a snapshot of the virus actively evolving within a host and serve as a valuable resource for studying its evolutionary dynamics. Some SNVs that confer higher viral fitness can spread among hosts and increase in prevalence. When the frequency of an SNV exceeds a defined population threshold (*e.g.*, 1%), it is classified as a single nucleotide polymorphism (SNP).

Previous research has examined SARS-CoV-2 genetic variation either at the population level focusing on SNPs, or at the intrahost level through the study of iSNVs [5–7]. To fully understand the virus’s evolutionary dynamics, it is essential to integrate both perspectives. In this study, we leverage a large-scale, high-quality in-house iSNV dataset to investigate the within-host evolutionary dynamics of SARS-CoV-2 and their relationship to population-level variants. Our dataset comprises SARS-CoV-2 genome sequences from over 8,000 patients, including 40 individuals with prolonged infections early in the pandemic, from whom paired specimens were collected at different time points. We identified more than 35,000 high-quality iSNVs, which we compared against known SNPs from the National Genomics Data Center (NGDC) [8].

Our analysis reveals that iSNVs are unevenly distributed across the SARS-CoV-2 genome, with a notably higher occurrence of C*>*U and G*>*U substitutions, consistent with previous studies on both iSNVs and SNPs [7, 9]. Variant allele frequency analysis shows that in cases of extended infection, a greater number of low-frequency variants (*e.g.*, frequency between 0.1 and 0.4) emerged, indicating active intrahost viral mutations in patients with prolonged infections. Elevated genetic diversity in these patients are also observed. Evolutionary models built based on the paired samples from the 40 patients reveal that the virus indeed exhibits very high substitution rates at the intrahost level, and the total number of iSNV accumulations increases over time. Meanwhile, analysis of the ratio of nonsynonymous to synonymous substitutions (dN/dS) indicates that the virus is under strong purifying selection within hosts, highlighting the complex and dynamic nature of intrahost viral evolution. At the population level, our results show that most iSNVs remain rare and do not reach the 1% threshold to become SNPs, suggesting that while many mutations arise within individuals, only a subset gain sufficient fitness or transmission advantage to persist in the broader population.

## 2 Methods

### 2.1 Study Population

We analyzed patient samples collected through the Cleveland Clinic Pathology and Laboratory Medicine Institute (PLMI) SARS-CoV-2 variant surveillance project [10]. Sample collection was facilitated by standardized clinical procedures implemented across the Cleveland Clinic healthcare system. Data extraction was carried out using a combination of approaches, including validated automated feeds from the institution’s electronic health records system (EPIC; EPIC Systems Corporation), manual data entry by trained study personnel, and custom scripts designed for large-scale data retrieval.

Based on the number of virus specimens collected per patient, the data were divided into two groups. In **Dataset A**, genome sequences of single virus samples were collected from each SARS-CoV-2 positive patient while **Dataset B** comprised paired sequences of two specimens collected from the same patient at different time points over the course of an infection. Dataset B was further subdivided: the initial samples from the 40 patients were designated as **Dataset B1**, and the corresponding subsequent samples were designated as **Dataset B2**.

### 2.2 Sequencing, Variant Calling, and Quality Control

Sample selection, library preparation, and next-generation sequencing were performed according to protocols established by the Cleveland Clinic sequencing facilities prior to the initiation of this work. Detailed methodologies have been documented previously [10,11]. Briefly, raw FASTQ reads were extracted using Illumina’s bcl2fastq (v2.20.0) tool and subsequently mapped to the Wuhan-Hu-1 reference genome (NC_045512.2) using the Burrows-Wheeler Aligner (BWA, version 0.7.15) [12]. Variant calling was performed using FreeBayes [13], with a minor allele fraction threshold of 0.1 for single nucleotide variants in both datasets. Data quality was ensured by monitoring mapping quality, Phred scores, and, when necessary, manual review. Identified mutations were annotated using snpEff [14].

Following variant calling, we applied a four-step filtering pipeline to ensure high-quality variant data for downstream analyses. The filtering steps were as follows:

I. **Depth Filtering:** For all variants in all samples, a minimum read depth of 100 was required. This threshold, consistent with established practices [15], helps distinguish true biological variation from sequencing noise.
II. **Strand Bias Filtering:** To eliminate variants showing strand-specific artifacts, we conducted Fisher’s Exact Test to assess the distribution of reference and variant alleles across the forward and reverse DNA strands. Variants were excluded if significant strand bias was detected (Fisher’s p-value ≤ 0.05).
III. **SNP Removal:** To focus specifically on intrahost single nucleotide variants (iSNVs), we excluded known population-level single nucleotide polymorphisms (SNPs), defined as variants with a prevalence above 1% in the population from the National Genomics Data Center (NGDC) database [8].
IV. **Region Filtering:** Variants located in intergenic regions were removed from the analysis due to the short length of these regions (0–50 bp each, totaling less than 150 bp across all 13 regions in the SARS-CoV-2 genome), which could introduce noise in region-specific analyses. However, variants located in the 5*^′^* and 3*^′^* untranslated regions (UTRs) were retained.

### 2.3 Variant Distribution and Mutational Spectrum

The mutational landscape of viral genomes is shaped by multiple factors, including mutation rates, selective pressures, and host-virus interactions. As viruses evolve, the distributions of variant sites and iSNVs, mutation patterns, and allele frequencies undergo dynamic changes over time [16]. Distinct distribution patterns of variant sites and iSNVs have been observed across different human SARS-CoV-2 clades [16]. Leveraging our large datasets, we analyzed the distribution of variant sites and iSNVs at three different levels: the whole genome, individual genes, and codons. We quantified their total numbers and computed their densities to gain insights into the evolutionary forces shaping the mutational landscape of the virus. Here, density is defined as the number of variant sites or iSNVs per kilobase per sample, a normalization to account for differences in gene lengths and sample sizes.

Previous studies have reported variation in immune responses across different age groups, sexes, and health conditions [17–19]. These differences are likely influenced by multiple biological and environmental factors. We investigated whether viral mutation patterns such as the number and distribution of iSNVs also vary among different demographic and clinical subgroups. These subgroups were stratified based on age, sex, race, comorbidity conditions (including pulmonary, immunologic, endocrine, and cardiac diseases), duration of infection, and the presence of non-synonymous iSNVs within the N-terminal exonuclease (ExoN) domain (ORF1ab amino acid position 5930 to 6450) of nonstructural protein 14 (NSP14). NSP14’s ExoN domain functions as a 3’ to 5’ exonuclease that provides a proofreading mechanism during viral RNA replication. Mutations within this domain may affect the overall fidelity of replication, thereby influencing the number and distribution of iSNVs throughout the genome. To ensure fair comparisons, we normalized the data by the sample size of each subgroup.

The mutational spectrum describes the relative frequencies of different types of nucleotide substitutions within a population. The mutational spectrum of SARS-CoV-2 is characterized by notable asymmetries compared to other RNA viruses [9], particularly an overrepresentation of C*>*U and G*>*U substitutions. We examined the mutational spectrum of iSNVs in our dataset and compared it with patterns observed in SNPs and previously reported iSNVs/SNVs in earlier studies.

### 2.4 Intrahost Allele Frequencies, Genetic Diversity and Genetic Distance

Sequence data obtained from each sample do not represent a single, uniform viral genome, but rather reflect a population of viruses with slight genetic variations. Accordingly, the variant allele frequency (VAF) in each sample can be interpreted as an estimate of the proportion of viruses within that population that carry specific genetic variants. To calculate the VAF at each variant site, we assumed that the sequencing reads covering the site represented a random sample from the viral population. The proportion of reads containing a given variant, relative to the total reads at that site, was thus treated as the population-level allele frequency. Using this approach, we calculated and compared VAFs across the two datasets.

For Dataset B, we further examined the dynamics of iSNVs by analyzing genetic diversity and genetic distance. Genetic diversity refers to the degree of variation in genetic sequences within a population and reflects capacity to adapt to environmental changes. In our analysis framework, we treated the two samples collected from each patient as representing temporally distinct viral populations. Specifically, the viral population in the first sample was assumed to have evolved over a short period, typically a few weeks, within the same host, giving rise to the viral population observed in the second sample. During this interval, the viral population was subject to evolutionary forces, including random mutation and natural selection. Our objective was to evaluate how genetic diversity changed over time and to quantify the genetic distance between the intrahost viral populations.

To calculate genetic diversity at each variant site, we used VAFs as estimates of allele frequencies. We then applied Nei’s measure of genetic diversity, which is based on the concept of heterozygosity [20], and defined as:

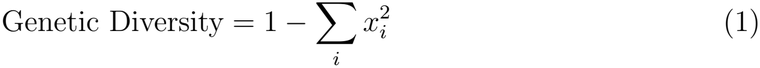

where *x_i_* denotes the frequency of the *i*-th allelic variant at a given site.

Several metrics are available to quantify genetic distance between populations [21]. In this study, we adopted a distance measure based on allelic frequency divergence [20,22,23]. For each iSNV site, the genetic distance between the two samples from the same patient was calculated as:

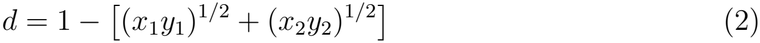

Here, the variant site is assumed to have at most two alleles; *x*_1_ and *x*_2_ denote their frequencies in the first sample, and *y*_1_ and *y*_2_ denote their frequencies in the second sample [23].

The genetic diversity of each sample was calculated by averaging the site diversity across all variant sites. We studied the change in genetic diversity in a patient over time via a linear regression. The overall genetic distance of each sample pair was calculated by averaging the genetic distances across all variant sites. To study the temporal trend of genetic distance, we performed linear regressions on the number of days between the two sample collection dates.

### 2.5 Intrahost Substitution Rate and Mutation Dynamics

Given the paired samples from each individual in Dataset B, we previously calculated the intrahost substitution rate using established evolutionary models (JC69 and F81) based on different VAF thresholds (0.25, 0.5, and 0.75) [11]. In this study, we extended that analysis by calculating the substitution rate using the F81 model with a lower VAF threshold of 0.1, which was used to call iSNVs.

At the individual level, we focused on the emergence and disappearance of viral variant sites within the infection period for each patient. The emergence (or “birth”) of a variant site refers to a genomic position where no variant was present in the initial sample, but a new variant appeared in the subsequent sample, likely due to mutation (*i.e.*, an added mutation). Conversely, the disappearance (or “death”) of a variant site refers to a position where a variant present in the initial sample was no longer detectable in the later sample, possibly due to purifying selection (*i.e.*, a deleted mutation). We analyzed the patterns of variant site birth and death across the genome and within specific gene regions to gain insights into their dynamics. We used a linear regression to analyze their overall trends over time. Furthermore, for different demographic and clinical subgroups, we also performed linear regression analysis for each individual group and compared the overall trends of added and deleted mutations over time for different subgroups.

### 2.6 Selection

In most evolutionary studies, natural selection is assessed using the ratio of non-synonymous to synonymous substitution rates, denoted as *dN/dS* [24–26]. Synonymous mutations are typically considered neutral and non-synonymous mutations are more likely subject to either positive or purifying selection [27]. Accordingly, a ratio of *dN/dS* ≈ 1 suggests neutral evolution, *dN/dS >* 1 indicates positive selection, and *dN/dS <* 1 reflects purifying selection.

The *dN/dS* ratio is calculated as follows:

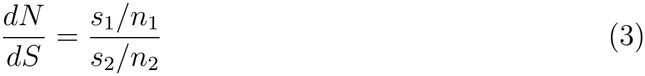

where *s*_1_ and *s*_2_ are the observed numbers of non-synonymous and synonymous mutations, respectively, and *n*_1_ and *n*_2_ represent the total numbers of non-synonymous and synonymous sites, respectively, which can be calculated based on the genomic coding structure [24–26]. More specifically, the nucleotide at each site within a coding region can potentially mutate into three alternative nucleotides, each of which may result in either a synonymous or a non-synonymous substitution. When counting the site as a synonymous or non-synonymous site, each possible mutation is weighted proportionally (*e.g.*, contributing 1/3) based on whether it leads to a synonymous or non-synonymous change.

To assess the reliability of the estimated *dN/dS* ratio, we calculated its standard error, defined as the standard deviation (*i.e.*, the square root of the variance) divided by the square root of the sample size *n*. To estimate the variance of the *dN/dS* ratio, we employed the delta method [28–30], which approximates the variance of a function of random variables using a first-order Taylor series expansion. Specifically, let the numbers of non-synonymous and synonymous substitutions in each sample be random variables *X* and *Y* , respectively. We assume that both *X* and *Y* are independently distributed according to Poisson distributions with parameters *λ_X_* and *λ_Y_* , which is appropriate given the discrete nature of mutation counts and the assumption of independence of mutations at different sites.

For a total of *n* samples, the total number of non-synonymous and synonymous mutations, denoted *s*_1_ and *s*_2_, are the sums of independent Poisson random variables:

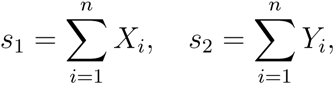

where *X_i_* and *Y_i_* represent the non-synonymous and synonymous substitution counts for sample *i*. As sums of independent Poisson variables, *s*_1_ and *s*_2_ also follow Poisson distributions with parameters *nλ_X_* and *nλ_Y_* , respectively.

With a slight abuse of notation, we use *s*_1_ and *s*_2_ to denote both the random variables and their observed values; the intended meaning should be clear from the context. The total numbers of non-synonymous and synonymous sites, *n*_1_ and *n*_2_, are determined based on the viral gene structure and are treated as constants. Therefore, the *dN/dS* ratio can be expressed as a function *g*(*s*_1_*, s*_2_) of two Poisson random variables:

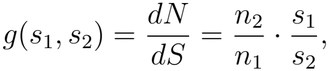

which is a constant multiplier times the ratio of two Poisson-distributed variables.

The delta method proceeds as follows. For the function *g*(*s*_1_*, s*_2_), its first-order Taylor expansion around the means (*nλ_X_, nλ_Y_* ) is given by:

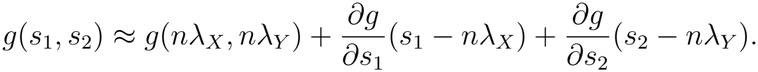

Assuming *s*_1_ and *s*_2_ are independent, the variance of *g*(*s*_1_*, s*_2_) can be approximated by:

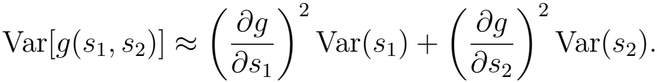

For the function 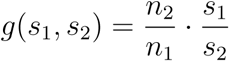, the partial derivatives are:

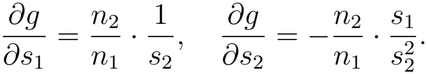

Substituting these into the variance expression and noting that for Poisson distributions, the mean and variance are equal, *i.e.*, Var(*s*_1_) = *nλ_X_* and Var(*s*_2_) = *nλ_Y_* , we obtain:

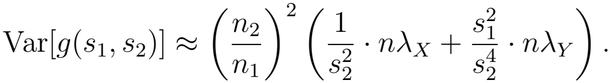

Notice that population means *nλ_X_* and *nλ_Y_* can be approximated using the sample means *s*_1_ and *s*_2_, *i.e.*, *nλ_X_* ≈ *s*_1_ and *nλ_Y_* ≈ *s*_2_, the expression simplifies to:

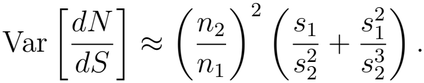

Thus, the standard error of the *dN/dS* estimate is:

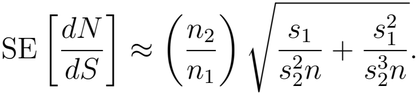

To test whether the *dN/dS* ratio significantly deviates from 1, we first apply the normal approximation to the two Poisson-distributed variables *s*_1_ and *s*_2_, *i.e.*,

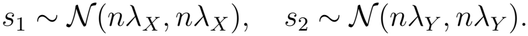

Accordingly, the quantities *dN* = *s*_1_*/n*_1_ and *dS* = *s*_2_*/n*_2_ are also approximately normally distributed:

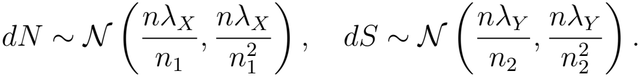

Instead of working directly on the ratio of two normal distributions (*i.e.*, to test whether *dN/dS* significantly differs from 1), we instead test whether the difference *dN* − *dS* significantly differs from 0. Since both *dN* and *dS* are approximately normal, their difference is also approximately normal:

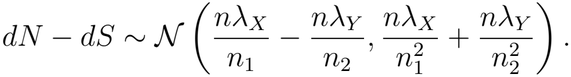

As before, we use the observed values *s*_1_ and *s*_2_ to approximate the population parameters *nλ_X_* and *nλ_Y_* . The distribution becomes:

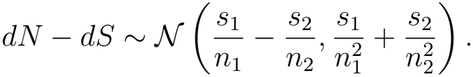

In this study, we computed and analyzed the *dN/dS* ratios both at the genome-wide level and for individual genes. For each estimation, we provided its standard error and tested whether the value was significantly deviated from 1. These analyses provided insights into the selective pressures acting on variants across different genomic regions and helped elucidate the evolutionary dynamics at both the gene and genome levels.

## 3 Results

### 3.1 Study population

**Dataset A** comprised virus samples from 8,740 COVID-19 positive patients, collected between March 11, 2020, and June 12, 2022, at the Cleveland Clinic. Among these patients, approximately 99% had complete or partial demographic information, including age, sex, and ethnicity. Patient ages ranged from as young as 12 days to as old as 101 years, with an median age of 47 years (interquartile range: 31 to 64 years). Approximately 56.97% of patients were identified as female and 41.64% as male; the remaining records had missing gender information. Ethnicity data were reported for about 70% of the cohort. Among those, a majority identified as White (56.27%).

**Dataset B** consisted of 80 samples from 40 patients, collected during the initial wave of the COVID-19 pandemic between March 17, 2020, and May 27, 2020 [11]. Two samples were obtained from each patient over a period ranging from 5 to 60 days (median: 13 days). This interval was chosen to minimize the likelihood of re-infection with a different strain. Comprehensive clinical outcome data for Dataset B were retrieved from the Cleveland Clinic COVID-19 Registry [31], which contains demographic, laboratory, and clinical information. This dataset was previously used in our earlier study to investigate intrahost mutation rates [11], where further methodological details can be found. In this study, the variables of interest include age, sex, race, infection duration, and comorbidities. The median patient age was 54 years, with an interquartile range (IQR) of [31, 66]. The cohort was evenly split by sex, with 20 men and 20 women. A majority of the patients (26 out of 40) were identified as White.

Patients were categorized into four comorbidity groups: *Endocrine* (including obesity and diabetes mellitus), *Cardiac* (including hypertension and coronary artery disease), *Pulmonary* (including asthma, obstructive sleep apnea, and chronic obstructive pulmonary disease), and *Immunologic* (including autoimmune diseases, current or prior history of cancer, and ongoing immunosuppressive therapy). The characteristics and distributions of both datasets are summarized in Table 1.

**Table 1:** Demographic and clinical (Dataset B only) information of patients in the study population.

| **Characteristics** | **Subgroup** | **Dataset A (8740)** | **Dataset B (40)** |
|---|---|---|---|
| **Age** | Age ≥ 50 | 3986 (45.61%) | 23 (57.5%) |
|  | Age < 50 | 4649 (53.19%) | 17 (42.5%) |
|  | Missing | 105 (1.20%) | 0 (0%) |
| **Gender** | Male | 3639 (41.64%) | 20 (50%) |
|  | Female | 4980 (56.98%) | 20 (50%) |
|  | Missing | 121 (1.38%) | 0 (0%) |
| **Race** | White | 4918 (56.27%) | 27 (67.5%) |
|  | Other | 1196 (13.68%) | 13 (32.5%) |
|  | Missing | 2626 (30.05%) | 0 (0%) |
| **Comorbidity** | Endocrine | N/A | 23 (57.5%) |
|  | Cardiac | N/A | 17 (42.5%) |
|  | Pulmonary | N/A | 8 (20%) |
|  | Immunologic | N/A | 6 (15%) |

### 3.2 Data Quality

Both datasets used in this study were of high quality, characterized by high sequencing coverage. As noted earlier in Section 2.2, a minimum read depth threshold of 100 was applied for any variant to be retained. Violin plots in Figure 1A, display the overall depth distributions of variant sites for Datasets A and B (including subsets B1 and B2), demonstrate that the majority of iSNVs were supported by read depths well above the threshold. The median read depth for all variants in Dataset A was 4,187 (IQR: [1,570, 7,785]), while for Dataset B, the median was 1,275 (IQR: [396, 4,233]). Similar results were obtained when we evaluated the average read depth per variant site across all samples within each dataset. The median of these average depths was 4,174 (IQR: [1,935, 7,550]) for Dataset A and 1,048 (IQR: [365, 3,828]) for Dataset B.

**Figure 1:**
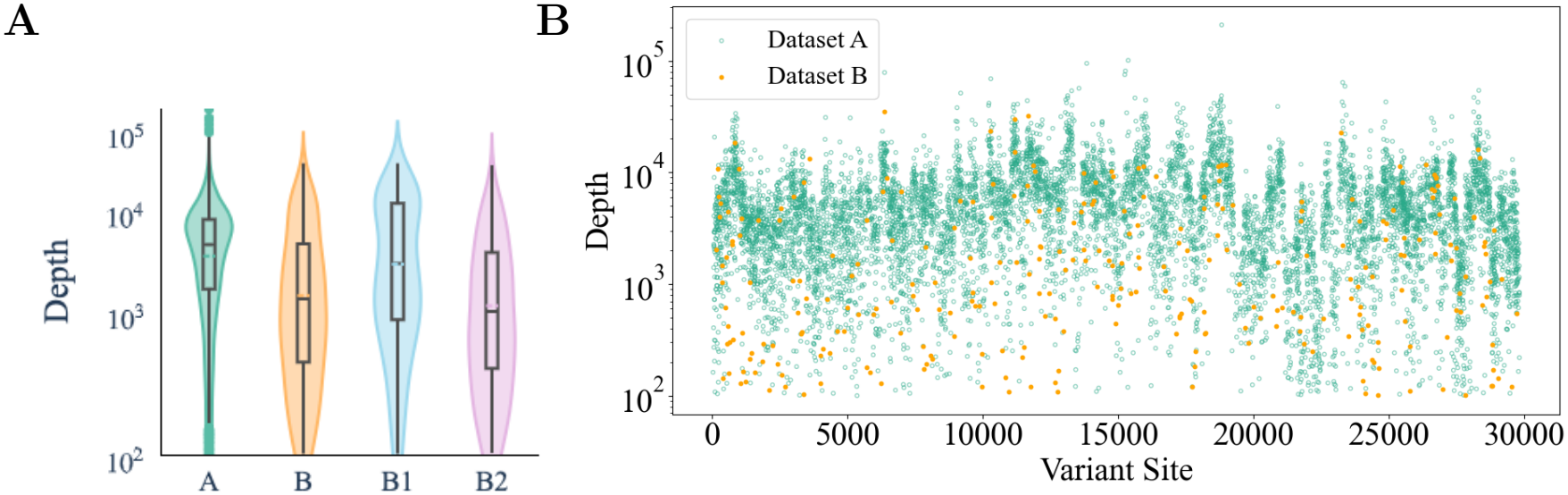
Both datasets have high read depths and genomic coverage. (A) Violin plots illustrate the distribution of read depths of variant sites across the datasets, while (B) shows the average read depth of variant sites across all samples along the genome positions for both datasets.

Moreover, variant sites with high read depths were consistently observed across the entire genome (Figure 1B), indicating no evidence of positional bias. These ultra-high read depths not only confirm the reliability of the called iSNVs, but also enable precise estimation of variant allele frequencies by leveraging the proportion of reads supporting variant alleles at each site within the viral population of each host.

### 3.3 Variant Site Distribution

After data preprocessing, we identified 34,997 variants across 8,344 sites from 7,542 samples in Dataset A (Figure 2A). On average, each sample contained 4.64 iSNVs (median: 4), corresponding to an average density of 0.1559 iSNVs/kb/sample and a median density of 0.1337 iSNVs/kb/sample. Figure 2B shows the distribution of samples by the number of variants they harbor, truncated at 20. A significant majority had fewer than 10 variants, while a small number of samples exhibited relatively high variant counts (the highest number of variants is 58 in one sample), which was also reflected by the outliers in the variant density boxplot (Figure 2C). Over 4,000 variant sites were singletons, occurred in a unique sample. A substantial majority (≥ 84%) appeared in fewer than five samples (Figure 2D), indicating that most variants are sporadic.

**Figure 2:**
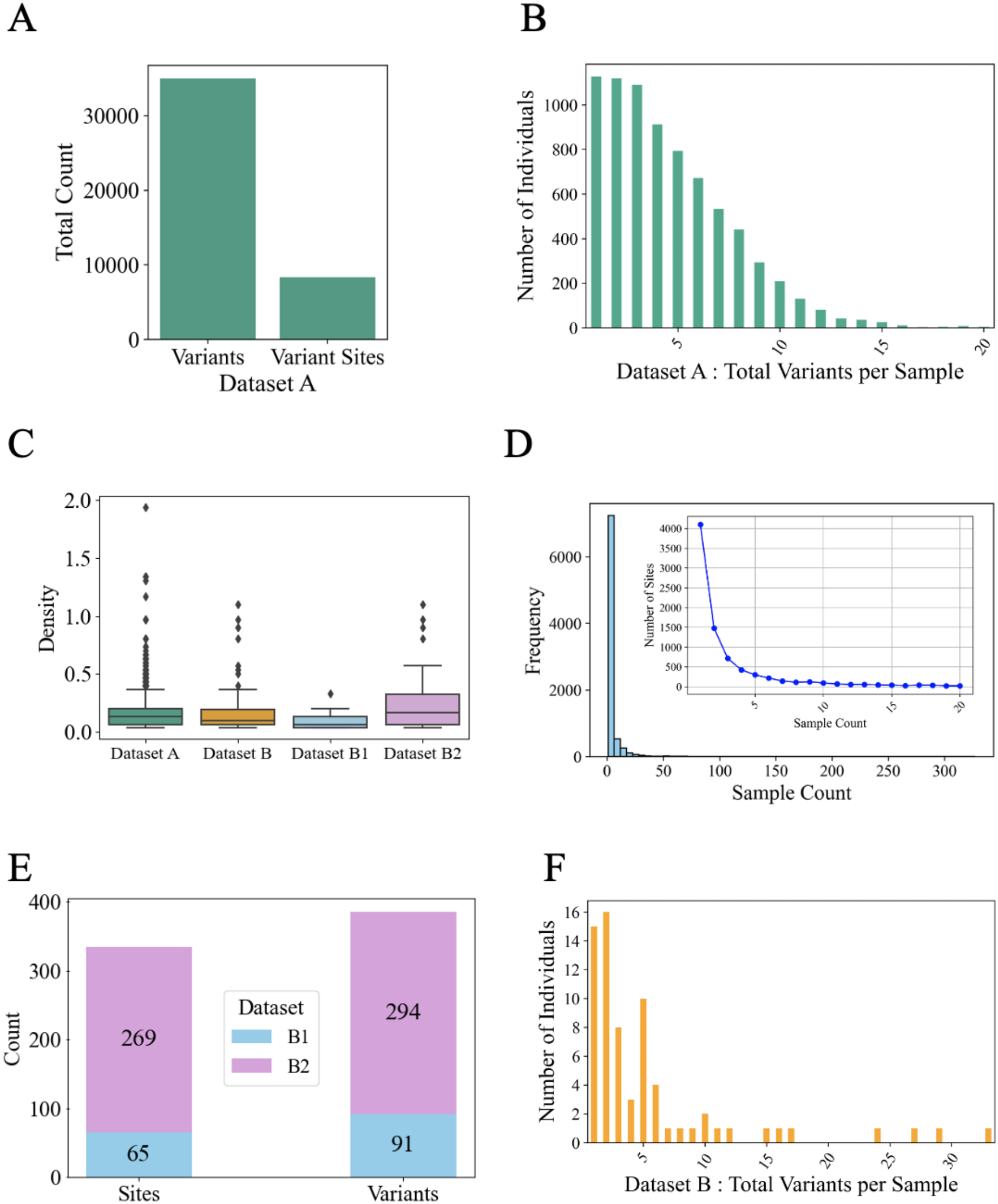
Characteristics of variants and variant sites of both datasets. (A) The total number of variants and the total number of sites present in Dataset A. (B) The numbers of the samples and their distribution based on the numbers of variants within each sample in Dataset A, truncated at 20 variants. (C) Box-plot of variant densities across datasets. The density is defined as the number of iSNVs per kb per sample. (D) The distribution of variant sites across samples in Dataset A. The insert shows the details of the left-bottom corner of the main figure, *i.e.*, the distribution of variant sites that occurred in less than 20 samples. (E) The numbers of variants and the variant sites present in the datasets B1 and B2. In total, 40 of the variant sites are shared by B1 and B2, resulting in 294 unique sites. (F) The distribution of total variants per sample of Dataset B.

In Dataset B, we identified 385 variants across 294 unique sites from 78 samples based on 39 patients (Figure 2E). The average number of iSNVs per sample was 4.94 (median: 3), with average and median densities of 0.1651 and 0.1003 iSNVs/kb/sample, respectively (Figure 2C). Samples from the later time point (Dataset B2) exhibited significantly more variants and variant sites compared to the initial time point (Figure 2E), suggesting an accumulation of mutations during prolonged infection, resulting in a higher density in B2 (Figure 2C). Similar to Dataset A, most samples in Dataset B harbored relatively few variants (≤ 6), though a few had as many as 33 (Figure 2F). Most variants were sporadic, with more than 200 variant sites being unique to single samples and none observed in more than eight samples.

#### 3.3.1 Variant Sites Are Unevenly Distributed among Genes

We examined the distribution of unique variant sites across the genome. In Dataset A, variant sites were found in all genes across the genome (Table 2), with an average density of 0.0372 sites/kb/sample, consistent with prior reports [15]. The distribution was uneven: the S gene had the lowest density (0.0346 sites/kb/sample), followed by ORF1ab, E, M, and ORF7b (Table 2, Figure 3A). Conversely, ORF7a exhibited the highest site densities (0.0591 sites/kb/sample), followed by ORF10 (0.0544 sites/kb/sample). Given the complexity and length of ORF1ab, we further analyzed the site density distribution inside ORF1ab. Site density varied significantly across non-structural proteins (NSPs) within ORF1ab (Table 2), with NSP2 showing the highest (0.0465 sites/kb/sample) and NSP16 the lowest density (0.0285 sites/kb/sample) (Figure 3B).

**Figure 3:**
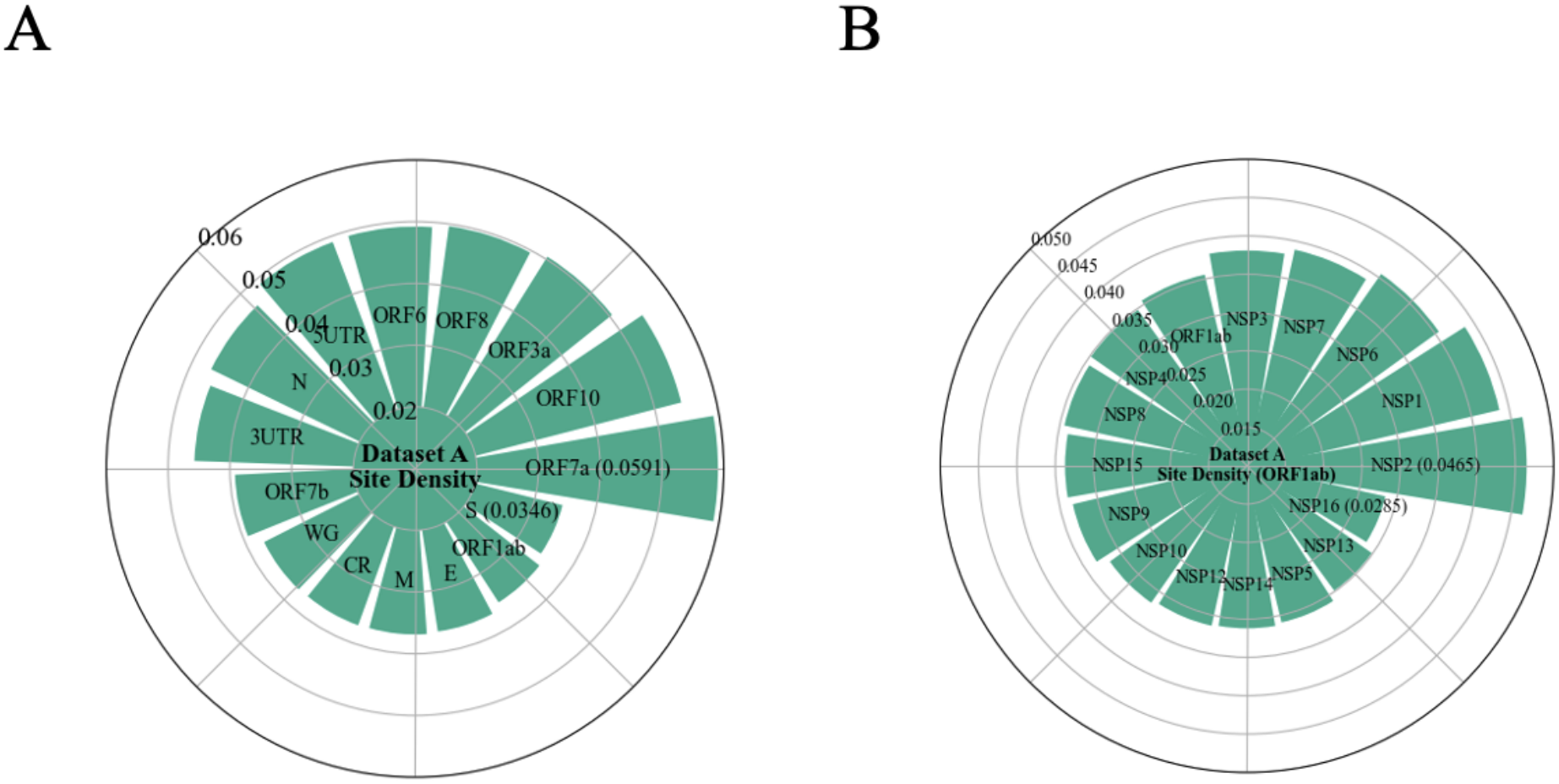
Variant sites in Dataset A were unevenly distributed across different genes (A) and different NSPs within ORF1ab (B). In subfigure A, WG stands for Whole Genome and CR stands for Coding Region.

**Table 2:** Unique variant site distribution across different genes and in different NSPs of ORF1ab in Dataset A. ∗: density is calculated as the average number of iSNV sites per sample per kb. †: excluding integenic regions, 5’ UTR and 3’UTR. ‡: excluding integenic regions.

| **Gene** | **Length** | **#Sites** | **Density\*(%)** | **Unit** | **Length** | **#Sites** | **Density\*(%)** |
|---|---|---|---|---|---|---|---|
| 5UTR | 265 | 98 | 4.9 | NSP1 | 540 | 178 | 4.4 |
| ORF1ab | 21290 | 5706 | 3.6 | NSP2 | 1914 | 671 | 4.7 |
| S | 3822 | 997 | 3.5 | NSP3 | 5835 | 1676 | 3.8 |
| ORF3a | 828 | 315 | 5.0 | NSP4 | 1500 | 394 | 3.5 |
| E | 228 | 63 | 3.7 | NSP5 | 918 | 214 | 3.1 |
| M | 669 | 186 | 3.7 | NSP6 | 870 | 266 | 4.1 |
| ORF6 | 186 | 69 | 5.0 | NSP7 | 249 | 73 | 3.9 |
| ORF7a | 366 | 163 | 6.0 | NSP8 | 594 | 154 | 3.4 |
| ORF7b | 132 | 39 | 4.0 | NSP9 | 339 | 85 | 3.3 |
| ORF8 | 366 | 137 | 5.0 | NSP10 | 417 | 100 | 3.2 |
| N | 1260 | 444 | 4.7 | NSP12 | 2795 | 661 | 3.1 |
| ORF10 | 117 | 48 | 5.4 | NSP13 | 1803 | 406 | 3.0 |
| 3UTR | 229 | 79 | 4.6 | NSP14 | 1581 | 372 | 3.1 |
| Coding† | 29264 | 8167 | 3.7 | NSP15 | 1038 | 264 | 2.4 |
| Genome‡ | 29758 | 8344 | 3.7 | NSP16 | 994 | 192 | 2.9 |

In Dataset B, a similar uneven distribution among genes was observed. However, due to the small sample size, many gene regions had only a few variant sites, rendering gene-level density estimates less reliable. At the whole-genome level, the average density was 0.1267 sites/kb/sample, 3.41 times higher than that of Dataset A. The difference was primarily due to the increased density in the subsequent samples with longer infection periods comparing to the initial samples (0.2318 sites/kb/sample average site density for Dataset B2 vs. 0.0560 sites/kb/sample for Dataset B1, Figure 2E).

Earlier studies have shown significant differences in variant site density estimation. For example, the estimated density in [7] was 10 times greater than the one estimated in [15] (0.53 iSNVs/kb/sample vs 0.041 iSNVs/kb/sample). The density estimated based on our data was within the range of the two studies [7, 15]. Variability in density estimation across studies is attributed to many factors such as differences in sample size, infection duration, preprocessing steps, and filtering thresholds. For instance, we used a VAF threshold of 10% and excluded known SNPs, while Ref. [7] used a lower threshold of 5%, resulting in a much higher density estimate than ours.

In addition to variant site densities, we also examined actual iSNV densities across genes for both datasets. While variant site density and iSNV density are correlated, they are not identical due to iSNV frequency differences. Overall trends were similar (supplementary materials (A1)).

#### 3.3.2 Variant Site and iSNV Distributions among Codon Positions

Using Dataset A, we analyzed variant site and iSNV distributions across codon positions. Dataset B was excluded due to limited variant counts at the gene level. In total, 2,315, 2,713, and 3,139 variant sites occurred at the first, second, and third codon positions, respectively (Table 3). A Chi-square goodness-of-fit test confirmed a non-uniform distribution (*p <* 10*^−^*^5^), with significant enrichment at the third codon position, where synonymous mutations are more likely. The first position had the least number of variant sites.

**Table 3:** Variant site and iSNV distributions across different codon positions at the genome, gene, and NSP levels.

| **Unit** | **# sites at 1<sup>st</sup> position** | **# sites at 2<sup>nd</sup> position** | **# sites at 3<sup>rd</sup> position** | **P-Value for sites** | **# iSNVs at 1<sup>st</sup> position** | **# iSNVs at 2<sup>nd</sup> position** | **# iSNVs at 3<sup>rd</sup> position** | **P-Value for iSNVs** |
|---|---|---|---|---|---|---|---|---|
| Genome | 2315 | 2713 | 3139 | <0.00001 | 8172 | 11239 | 14652 | <0.00001 |
| ORF1ab | 1557 | 2001 | 2148 | <0.00001 | 4956 | 8085 | 8802 | <0.00001 |
| S | 288 | 283 | 426 | <0.00001 | 917 | 1127 | 2363 | <0.00001 |
| ORF3a | 107 | 101 | 107 | 0.8920 | 677 | 542 | 715 | <0.00001 |
| E | 21 | 17 | 25 | 0.4668 | 44 | 34 | 69 | <0.00001 |
| M | 61 | 42 | 83 | 0.0011 | 148 | 196 | 462 | <0.00001 |
| ORF6 | 18 | 24 | 27 | 0.4013 | 54 | 122 | 178 | <0.00001 |
| ORF7a | 61 | 51 | 51 | 0.5415 | 426 | 177 | 304 | <0.00001 |
| ORF7b | 13 | 12 | 14 | 0.9260 | 62 | 50 | 132 | <0.00001 |
| ORF8 | 46 | 47 | 44 | 0.9502 | 249 | 299 | 358 | <0.00001 |
| N | 126 | 120 | 198 | <0.00001 | 562 | 550 | 1135 | <0.00001 |
| ORF10 | 17 | 15 | 16 | 0.9394 | 77 | 57 | 134 | <0.00001 |
| NSP1 | 58 | 47 | 73 | 0.0567 | 196 | 79 | 306 | <0.00001 |
| NSP2 | 202 | 201 | 268 | 0.0014 | 815 | 683 | 1330 | <0.00001 |
| NSP3 | 487 | 504 | 685 | <0.00001 | 1456 | 1821 | 2934 | <0.00001 |
| NSP4 | 107 | 116 | 171 | 0.0001 | 311 | 563 | 889 | <0.00001 |
| NSP5 | 59 | 46 | 109 | <0.00001 | 155 | 123 | 443 | <0.00001 |
| NSP6 | 82 | 77 | 107 | 0.0543 | 342 | 239 | 342 | <0.00001 |
| NSP7 | 17 | 20 | 36 | 0.0137 | 71 | 58 | 182 | <0.00001 |
| NSP8 | 37 | 49 | 68 | 0.0086 | 98 | 309 | 205 | <0.00001 |
| NSP9 | 20 | 24 | 41 | 0.0124 | 113 | 140 | 143 | <0.00001 |
| NSP10 | 26 | 28 | 46 | 0.0263 | 62 | 65 | 130 | <0.00001 |
| NSP12 | 155 | 314 | 192 | <0.00001 | 415 | 1204 | 394 | <0.00001 |
| NSP13 | 88 | 205 | 113 | <0.00001 | 251 | 865 | 492 | <0.00001 |
| NSP14 | 90 | 173 | 109 | <0.00001 | 292 | 967 | 582 | <0.00001 |
| NSP15 | 77 | 109 | 78 | 0.0233 | 206 | 543 | 305 | <0.00001 |
| NSP16 | 52 | 88 | 52 | 0.0012 | 173 | 426 | 125 | <0.00001 |

Gene-level analysis revealed significant codon-position biases in ORF1ab, S, N (*p <* 10*^−^*^5^), and M (*p* = 0.0011), but not in other genes/ORFs (Table 3), showing that great variations existed in variant site distributions across codon positions for different genes. Within ORF1ab, all NSPs showed uneven distributions (Table 3). Most *p*-values of the NSPs are smaller than 0.05, with two of them being around 0.05 (0.0567 for NSP1 and 0.0543 NSP6). Specifically, NSP1–NSP10 had more variants at position 3, while NSP12–NSP16 showed enrichment at position 2, highlighting complex local patterns across different functional units.

We further analyzed iSNV distributions by codon position at the genome, gene, and NSP (within ORF1ab) levels (Table 3). Genome-wide, iSNVs were most frequent at the third codon position (14,652), followed by the second (11,239) and then the first (8,172). At the gene level, most genes followed this trend and had significant more iSNVs at the third codon position, except ORF7a, which had the highest iSNV count at the first position, followed by the third position. Among the NSPs, NSP1–NSP5, NSP7, and NSP10 had the highest iSNV counts at the third position. NSP12–NSP16 had the highest at the second position. Other NSPs exhibited unique patterns. NSP6 had similar counts at positions 1 and 3, but higher than position 2. NSP8 had the highest iSNV counts at position 2. NSP9 had similar counts at positions 2 and 3, but higher than position 1.

In summary, while variant sites and iSNVs were generally enriched at the third codon position, local patterns varied. Importantly, this enrichment does not directly imply a predominance of synonymous mutations. We observed significantly more non-synonymous sites (5777) than synonymous sites (2390), and significantly more non-synonymous iSNVs (21,448) than synonymous ones (12,615). These distributions reflect the complex dynamics of potentially many evolutionary forces such as mutations, selection, virus-host interactions.

#### 3.3.3 Variant Distribution in Different Subgroups

We compared the variant site and iSNV distributions among different subgroups defined based on age, gender, race, infection duration, and underlying health conditions based on Dataset B. However, there were no significant differences in terms of the number of iSNV sites and the number of iSNVs among different subgroups (Supplementary Materials A2).

We further investigated iSNV density in dataset B by separating the patients into two groups based on whether non-synonymous iSNVs exist or not in the ExoN domain of NSP14 of any initial or subsequent samples [11], denoted as ΔNSP14 and wtNSP14 groups respectively. Prior research has shown that mutations in NSP14 are linked to an increased mutation burden across the viral genome [32]. Our previous study also demonstrated that the mutation rate was significantly higher in the ΔNSP14 group compared to the wtNSP14 group at lower allele frequencies [11]. In this work, at the variant allele frequency of 0.1, we observed 205 iSNVs in 12 patients (from either sample) in the ΔNSP14 group (density: 0.5713 iSNVs/kb/sample) and 189 iSNVs in the rest 27 patients in the wtNSP14 groups (density: 0.2341 iSNVs/kb/sample), showing that iSNVs were significantly enriched in the ΔNSP14 group (*t*-test p-value: 0.0140). Similarly, in terms of iSNV sites, there were 151 iSNV sites in the ΔNSP14 group (density: 0.5128 sites/kb/sample) and 184 iSNV sites in the wtNSP14 group (density: 0.1870 sites/kb/sample), showing that iSNV sites were also significantly enriched in the ΔNSP14 group (*t*-test p-value: 0.0114). Our data support the hypothesis that existence of non-synonymous mutations within the ExoN domain of NSP14 contributes to the increased intrahost mutations at the genome level.

### 3.4 Mutational Spectrum

The SARS-CoV-2 genome, like other coronaviruses, is AU-rich. In the reference genome (NC_045512), U constitutes ∼32.1%, A ∼29.9%, C ∼19.6%, and G ∼18.4%. Among variant sites in Dataset A, however, C and G were overrepresented (31.0% and 23.8%, respectively), while A and U were underrepresented (19.5% and 25.7%). Although CG sites comprise only 38.0% of the genome, they account for 54.8% of variant sites. Moreover, ∼70.7% of mutations at CG sites resulted in U, further increasing the genome’s U content.

Consistent with previous studies [9], we observed strong asymmetry in the mutational spectrum at the iSNV level from both datasets, dominated by C*>*U and G*>*U substitutions (Figure 4A, B). C*>*U substitutions accounted for 42.0% and 56.6% of mutations in Datasets A and B, respectively, comparable to the 46.5% reported at the SNP level [9]. In addition, strong directional mutations were also observed at the iSNV level, with a much higher rate of C*>*U than U*>*C substitutions. The ratios of C*>*U to U*>*C mutations were 2.8 (Dataset A) and 3.9 (Dataset B), which were slightly lower than the 4.9 reported for SNPs [9]. Similarly, G*>*U substitutions were significantly more frequent than U*>*G, with ratios of 8.6 and 4.3 for Datasets A and B, respectively. However, the ratios were much smaller than the one reported at the SNP level, which was 14 [9]. These differences may be attributed to active selection acting on iSNVs. At the population level, iSNVs can either increase in frequency and eventually become SNPs under positive selection, or decline in frequency and become extinct due to purifying selection. Our data support the hypothesis that both positive selection on C*>*U and G*>*U mutations, and purifying selection on U*>*C and U*>*G mutations, are plausible and may occur simultaneously. This would lead to increasing frequencies of C*>*U (and G*>*U) mutations and decreasing frequencies of U*>*C (and U*>*G) mutations at the population level, resulting in elevated C*>*U over U*>*C and G*>*U over U*>*G substitution ratios at the SNP level.

**Figure 4:**
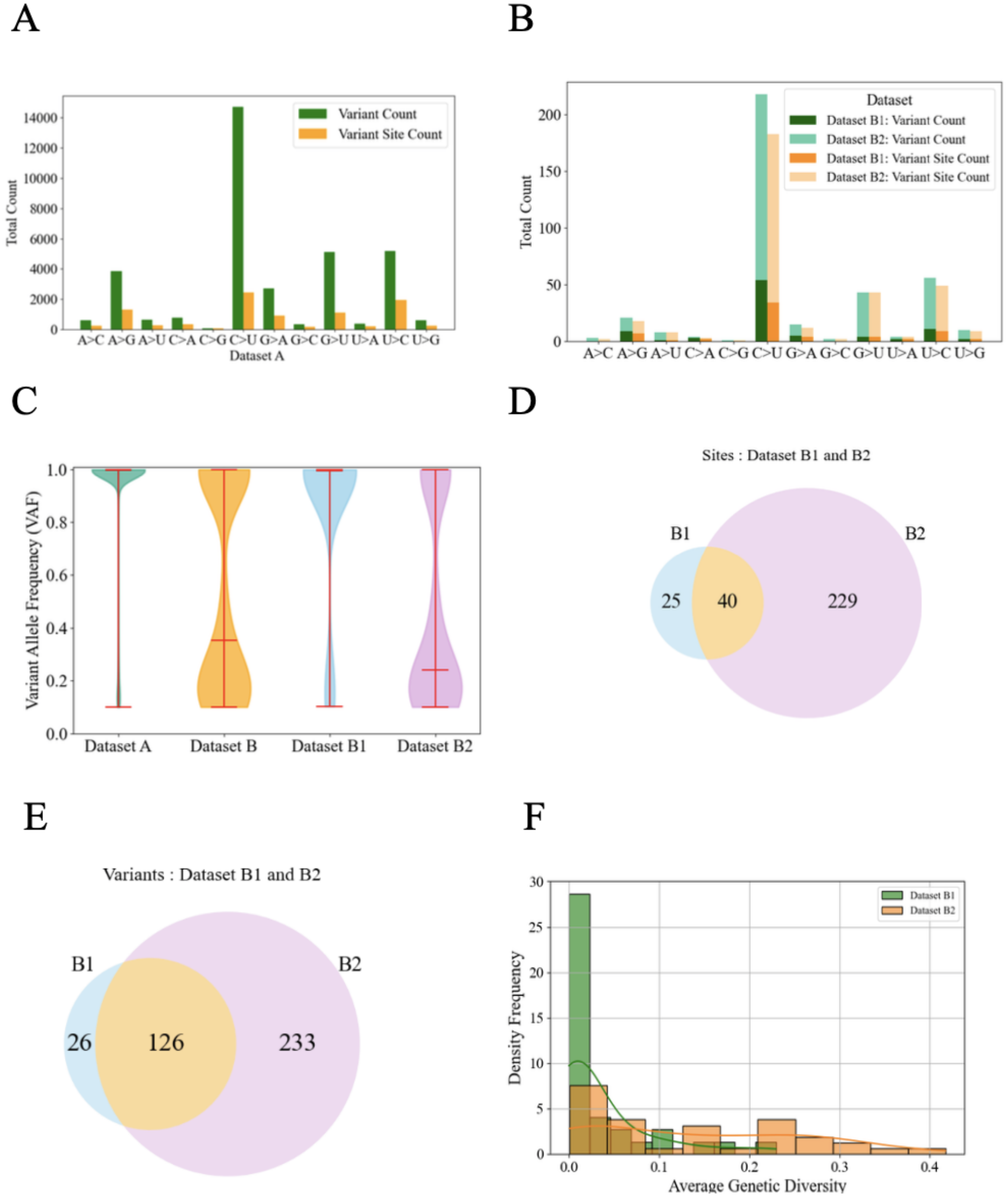
Results on spectrum and diversity analysis. Mutational Spectrum of (A) Dataset A and (B) Datasets B, B1 and B2. (C) Variant allele frequency distributions among different datasets. Venn Diagrams showing the differences and overlaps of variant sites (D) and iSNVs (E) of Datasets B1 and B2. (F) Distributions of genetic diversity of Datasets B1 and B2.

This trend is especially evident when examining the discrepancy between the frequencies of mutation sites and the frequencies of actual iSNVs in Dataset A (Figure 4A). Specifically, 26.6% of mutation sites involved a C*>*U substitution, while 21.1% involved a U*>*C substitution (orange bars in Figure 4A). In contrast, 42.0% of all mutations were C*>*U, whereas only 14.8% were U*>*C (green bars in Figure 4A). This suggests that C*>*U substitutions either arose independently in different samples more frequently, or had already gained significant prevalence within the population, both indicative of positive selection on C*>*U mutations.

For Dataset B, the difference was less pronounced (Figure 4B), likely due to two factors. First, the sample size of Dataset B (40 pairs) was much smaller than that of Dataset A (∼8000). Second, many of the observed mutations in Dataset B were newly introduced in the subsequent samples and had not yet gained prevalence in the population. This effect was more apparent when Dataset B was divided into two subsets: Dataset B1 and Dataset B2. In Dataset B2, the fraction of mutation sites involving C*>*U substitutions closely matched the overall fraction of C*>*U mutations (Figure 4B).

In terms of transition versus transversion mutations, it is unsurprising to observe a higher number of transitions than transversions. For instance, mutations occurring at AU sites were predominantly transitions, such as A*>*G and U*>*C. The overall transition-to-transversion ratios were 3.1 and 4.1 for Dataset A and Dataset B, respectively. Among all transversions, the G*>*U substitution was the most prevalent, accounting for nearly 60% of all transversion events. These observations regarding iSNVs are largely consistent with those observed for SNPs and may be attributed to similar underlying mechanisms, such as host-mediated RNA editing processes [33, 34].

### 3.5 Intrahost Allele Frequencies, Genetic Diversity, and Genetic Distance

#### 3.5.1 Intrahost Allele Frequencies

The sequence data obtained from each sample represents a mixture of distinct viral variants. Therefore, the variant allele frequency from each sample can be interpreted as an estimate of the proportion of viruses carrying specific variants within the population.

In Dataset A, most iSNVs exhibited VAFs greater than 0.9, although a small fraction had VAFs ranging from 0.1 to 0.2 (Figure 4C). In contrast, Dataset B displayed a more diverse distribution of VAFs (Figure 4C), with the majority of iSNVs falling between 0.1 and 0.4, followed by a group with VAFs between 0.8 and 1.0. A relatively small portion of iSNVs had VAFs in the intermediate range of 0.4 to 0.8. We hypothesized that this difference in VAF distributions between Dataset A and Dataset B may be attributed to some patients from Dataset B with prolonged infections. To explore this, we examined the VAF distributions in two subsets of Dataset B: the initial samples (B1) and the subsequent samples (B2). The results (Figure 4C) showed that the VAF distribution in B1 closely resembled that of Dataset A, with a greater proportion of high-VAF iSNVs. In contrast, B2 exhibited a significantly higher number of low-VAF variants.

These dynamics and distributions suggest that each sequencing effort captured a snapshot of an actively evolving viral population. In the initial samples (Dataset A and B1), collected shortly after infection, most variants were already prevalent in the viral population and thus showed high VAFs. A smaller proportion of newly emerged mutations, present at lower frequencies, reflected ongoing intrahost evolution during the incubation period. In the subsequent samples (Dataset B2), the virus had persisted and continued to evolve within the host, resulting in the accumulation of additional mutations that appeared with lower VAFs.

The Venn diagrams in Figures 4D and 4E further support this observation, showing that more variant sites and more iSNVs were identified in Dataset B2. The patterns, dynamics, and eventual fate of these mutations are shaped by various evolutionary forces operating within the virus-host environment. Studying these patterns may provide valuable insights into viral adaptation and help reveal the functional significance of specific mutations.

#### 3.5.2 Genetic Diversity and Genetic Distances Within Host Samples

When comparing the distributions of the average genetic diversity of individual samples from Datasets B1 and B2, we found that Dataset B2 exhibited significantly higher genetic diversity compared to Dataset B1 (Figure 4F) (p-value = 0.0018 based on the Kolmogorov–Smirnov test). This was consistent with the difference in variant allele frequency distributions of the two datasets observed earlier (Figure 4C) and further confirmed that increased overall diversity in patients with prolonged infection. The result was also consistent with a previous study [6], which also highlighted the increased genetic diversity of SARS-CoV-2 viral populations within individual hosts. However, the increase of average genetic diversity did not correlate well with the duration between the two sample-collection time points (Supplementary Figure 1A in A3). Two factors might contribute to this: the limited time spans between the paired samples and the limited sample size.

We further checked the average genetic distances for all paired samples and the differences of genetic distances among different subgroups based on patient demographics and comorbidity, as well as existence of iSNVs in the N-terminal exonuclease (ExoN) domain of the nonstructural protein 14 (NSP14) region [11]. We assessed the relationship of genetic distances of all pairs and the durations between sample collections based on the linear regression analysis. Average genetic distances showed an increasing trend over time (Supplementary Figure 1B). Among different subgroups, we observed that the immunosuppressed patient group had significant higher average genetic distance compared to the non-immunosuppressed patient group (0.477 vs. 0.222, Welch’s t-test p-value = 0.0013), which was consistent with the elevated mutation rates in the immunosuppressed patients. While the finding provide clear preliminary evidence of a difference between two groups, the modest size of the immunosuppressed group (n = 6) constrains generalizability and merits replication in an expanded, independent dataset. We also observed significant differences in genetic distance between samples with (ΔNSP14) and without (wtNSP14) non-synonymous mutations in NSP14. However, results showed that ΔNSP14 group had lower average genetic distances compared with wtNSP14 group (0.201 vs. 0.319, Welch’s t-test p-value = 0.0032). This somewhat counter-intuitive observation might be due to the inherit difficulty of not knowing when the mutations in the ExoN domain (ORF1a/b amino acid position 5930 to 6450) actually occurred. What we did was to place patients with any of the isolates (either initial or subsequent) containing non-synonymous mutations of NSP14 in the ΔNSP14 group. However, mutations in NPS14 in the initial samples and mutations in the subsequent samples might have very different impact on the overall mutational landscape at the whole genome level.

### 3.6 SARS-CoV-2 Exhibits High Substitution Rate

Our previous study on intrahost viral substitution rates using Dataset B [11] estimated a substitution rate of 93.6 [95% CI: 90.8–96.4] substitutions per genome per year at a VAF threshold of ≥ 0.25. When using a lower VAF threshold of 0.1, the estimated substitution rate based on the F81 model [35] increased to 257.3 [95% CI: 252.6–262.1] substitutions per genome per year. This elevated rate is consistent with, and helps explain, the relatively high number of mutations observed within the short time frame, typically several weeks between paired samples.

The estimated intrahost substitution rate is approximately an order of magnitude higher than the population-level substitution rate [36], a pattern that is not uncommon in viral evolution. Prior studies have reported substantial discrepancies between substitution rates measured at the intrahost and population levels [37]. Moreover, substitution rate estimates are known to be both time- and frequency-dependent, particularly in retroviruses such as HIV and SIV (simian immunodeficiency virus) [37].

Overall, we observed a greater number of newly added iSNVs in Dataset B2 compared to Dataset B1. Specifically, 233 novel iSNVs were identified in B2 that were not present in B1, spanning 28 samples and accounting for 60.52% of the total iSNVs in Dataset B2. This finding indicates that substitutions occurred in many patients over the relatively short time intervals between sample collections (Figures 4D and 4E). There were 126 iSNVs in Dataset B2 that were also observed in Dataset B1, suggesting they persisted over time. We also observed 26 iSNVs that were detected in Dataset B1 but not in Dataset B2. Given the short time span between the paired samples, it is highly unlikely that these 26 iSNVs reverted back to the original nucleotides in the reference genome. A more plausible explanation is that these mutations were likely deleterious and were subsequently removed from the viral population through purifying selection within the host.

At the individual level, the number of added iSNVs exceeded the number of removed iSNVs for most patients, as shown in Figure 5A. However, when patients were ordered by the number of days between the two sample collection dates, no clear trend was observed in the numbers of added, removed, or shared iSNVs relative to the duration of infection. At the gene level, we similarly found that the number of added variants exceeded the number of removed variants across all genes (Figure 5B). These findings support the conclusion that, within the host, the virus undergoes a high rate of mutation, which is subsequently shaped by purifying selection acting to eliminate deleterious variants.

**Figure 5:**
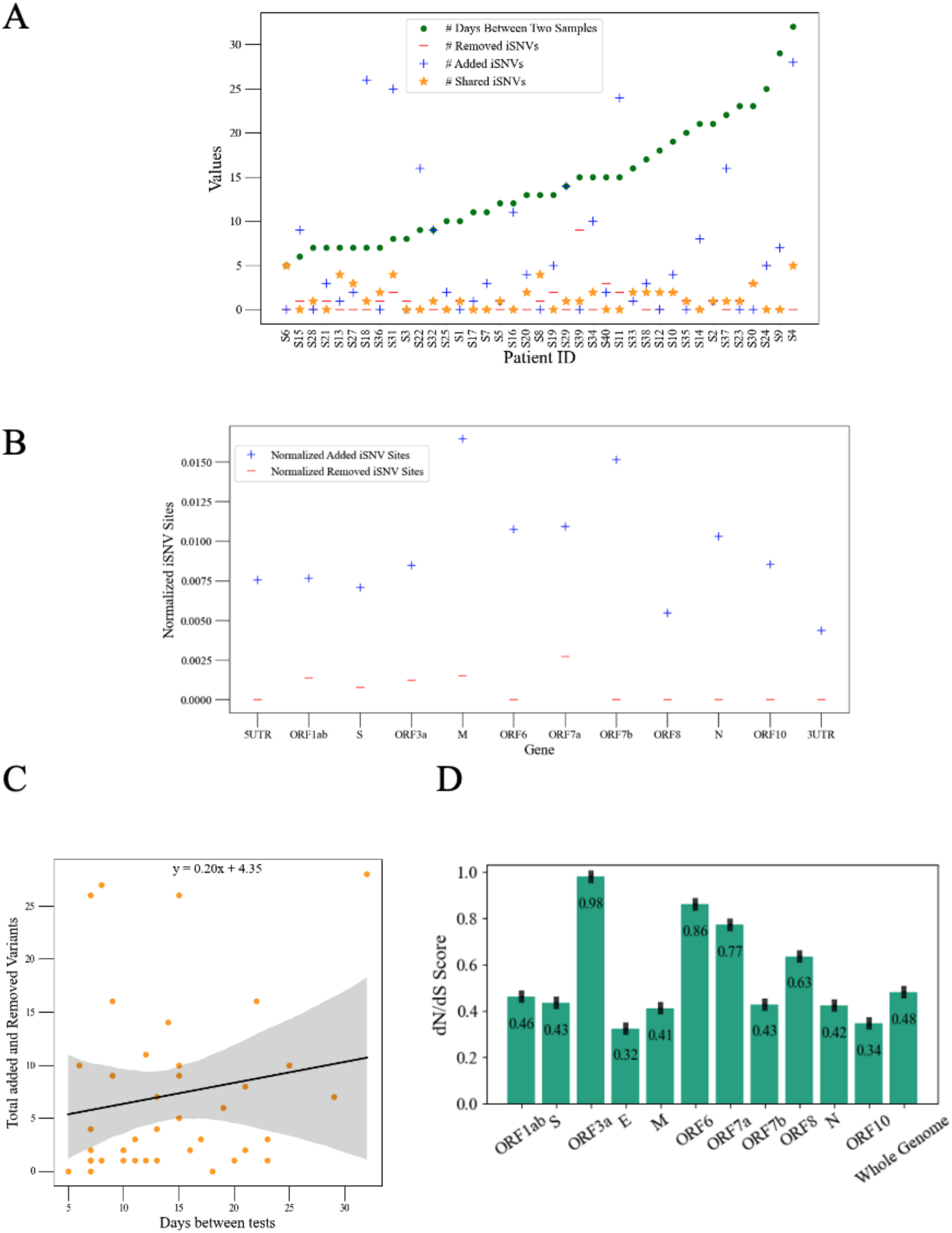
Detailed substitution and selection results based on Dataset B. (A) The numbers of added, removed, and shared iSNVs of each paired sample. The patients were ordered based on the length of the time period between the dates that the two samples were collected from each patient. (B) Normalized added and removed mutations across different genes. (C) iSNV variant summary across days between tests. (D) Gene level *dN/dS* ratio based on Dataset A. The error bars represent the confidence intervals that were calculated based on the standard errors.

Given the evidence of ongoing mutations in patients with prolonged infections, we further investigated the temporal dynamics of intrahost iSNVs. Specifically, we performed a linear regression analysis between the total number of different iSNVs observed in each patient, comprising both added and removed variants, and the number of days between the collection dates. As shown in Figure 5C, we observed a positive trend indicating that the total number of mutations increased over time. This observation is consistent with previous studies [7]. However, the model did not reach statistical significance (p-value = 0.3165), likely due to the limited sample size in Dataset B and the inherent variability in iSNV dynamics. We also examined the mutation dynamics among different subgroups based on demographics or medical conditions. All the subgroups also showed increased number of variants over time. However, no significant differences in accumulation rates were found among different subgroups (Supplementary Materials A.4).

### 3.7 Strong Purifying Selection on iSNVs

Based on the differences in iSNVs and iSNV sites between Datasets B1 and B2, we observed that some iSNVs present in samples from Dataset B1 were not detected in Dataset B2, suggesting that these variants were subject to purifying selection pressure. To quantify this selection, we examined non-synonymous and synonymous mutations and calculated the *dN/dS* ratio using the combined dataset (*i.e*., Dataset B).

In total, we identified 261 non-synonymous iSNVs across 204 sites and 119 synonymous iSNVs across 86 sites in Dataset B. Although the absolute number of non-synonymous mutations exceeded that of synonymous ones, the *dN/dS* ratio after accounting for the total number of non-synonymous and synonymous sites was 0.62 (CI : [0.41, 0.83]). This value is significantly less than 1 (p-value *<* 0.0001, two-tailed z-test, see Methods), indicating strong purifying selection, consistent with previous findings that the viral genome is under evolutionary constraint.

Given the relatively small sample size in Dataset B, we also computed the *dN/dS* ratio for the larger Dataset A. In total, we identified 21,448 non-synonymous iSNVs from 5,777 sites and 12,615 synonymous iSNVs from 2,390 sites. The resulting *dN/dS* ratio was 0.48 (CI: [0.46, 0.50]), which is also significantly less than 1 (p-value *<* 10*^−^*^28^, two-tailed z-test), again indicating strong purifying selection—consistent with many previous studies at the SNP level [38].

Owing to the larger sample size in Dataset A, we were also able to estimate *dN/dS* ratios at the gene level. Most genes, including *S*, *M*, *E*, *N*, and *ORF1ab*, exhibited significantly low *dN/dS* values (Figure 5D), further supporting the presence of purifying selection acting to preserve the integrity of essential viral genes by removing deleterious mutations.

### 3.8 iSNVs and SNPs

At the intrahost level, we primarily observed high mutational activity followed by purifying selection. In this subsection, we further examined the behavior of iSNVs at the population level using Dataset A, which contained a greater number of iSNVs across more samples compared to Dataset B. As noted earlier, most iSNVs were rare, even within the study population (Figure 2D). Many of these rare variants are subject to an additional layer of purifying selection at the population level primarily due to transmission bottlenecks, and are unlikely to reach the frequency required to become SNPs in the broader population. Consequently, they are eventually lost. On the other hand, as evidenced by the rising strains over time during the COVID pandemic and their signature mutational profiles, the accumulation of mutations over time allows some variants to reach sufficiently high frequencies and become established as SNPs, indicating signals of positive selection at the population level.

To investigate the dynamics of possible iSNV fixation, we focused on a subset of iSNV sites in Dataset A that exhibited a prevalence of at least 0.1% within the study population. We identified a total of 969 such sites, 938 of which were located in coding regions. Among these coding sites, 576 (61%) were non-synonymous and 362 (39%) were synonymous. We further examined the presence and frequencies of these variants in a much larger, global population using data from the National Genomics Data Center (NGDC). Among the 969 local sites, 527 were observed in at least 0.1% of the global population. Of these, 502 were in coding regions, comprising 302 (60%) non-synonymous and 200 (40%) synonymous sites. Overall, we did not observe a clear correlation between variant frequencies in the local and global populations (Supplementary Figure 3 in A5). Moreover, the calculated *dN/dS* ratio for these variants was 0.32 (CI : [0.29, 0.37]) (p-value *<* 10*^−^*^28^), suggesting that even relatively frequent variants in the local population are subject to strong purifying selection at the intrahost level, and most are unlikely to reach fixation globally.

Although we did not directly detect positive selection at the intrahost level, positive selection remains a key evolutionary force at the population level, as evidenced by the eventual fixation of many important mutations during the pandemic, leading to the emergence and dominance of new viral strains over time.

## 4 Discussion and Conclusions

In this study, by leveraging two high quality datasets, we have conducted a comprehensive investigation on various properties and patterns of intrahost variants and variant sites, and tried to understand the driving forces shaping the mutational landscape of SARS-CoV-2 at the within-host level. We observed uneven distributions of variants and variant sites across different genes and different codon positions. Low variant site densities observed in critical genes such as S gene and significant variant site enrichment in the third codon position suggest selection pressures to preserve the essential functions of the genome. The average site density of Dataset A aligned closely with the values reported in previous literature [15]. Dataset B demonstrated a higher average site density, mostly due to the samples in Dataset B2 with prolonged infection compared to dataset A and samples in [15].

We summarized the mutational spectrum and compared it with the patterns observed in SNPs. At the iSNV level, we observed strong asymmetry in the mutational spectrum, dominated by C*>*U and G*>*U substitutions, which is consistent with previous studies. Comparison of directional mutation ratios of iSNVs with those from SNPs supported the hypothesis that both positive selection and purifying selection might occur simultaneously, but act on different type of mutations, further increasing the abundance of C*>*U and G*>*U mutations at the SNP level.

By treating the variant allele frequency as the intrahost allele frequencies, we studied the dynamics of genetic diversity and calculated genetic distances. Variant allele frequency analysis based on the paired samples (Dataset B) have shown that a significant portion of iSNVs had variant allele frequency between [0.1, 0.4], suggesting active intrahost viral evolution in patients with prolonged infection. Most of the variants with low VAFs were from the subsequent samples of the patients (Dataset B2), which led to increased genetic diversity in those samples. The genetic distances between paired samples have shown slight increase over time. For the immunosuppressed patient group, significant higher average genetic distance was observed compared to the non-immunosuppressed patient group.

Our analysis based on Dataset B estimated the intrahost substitution rate was about 257 substitutions per genome per year at the VAF threshold of 0.1, an order of magnitude higher than the population-level substitution rate. These mutations were subject to strong purifying selection, with the estimated *dN/dS* ratios of 0.62 and 0.48 for Datasets B and A, respectively. The interesting dynamics suggests that through active mutations, the virus might be able to increase the chance in identifying mutations that improve its fitness; at the same time, it relied on strong purifying selection to eliminate deleterious mutations.

The large volume and diversity of genomic data collected for SARS-CoV-2 offer a unique and powerful opportunity to study the virus in detail. With millions of sequences obtained from around the world across different stages of the pandemic, researchers have the opportunity to study viral evolution. On the other hand, public databases such as GISAID have limitations. The majority of sequences in public databases have no clinical data associated with them. When submitting their sequences, different labs might have adopted different quality control criteria. By leveraging an in-house dataset, we were able to investigate some key questions related to intrahost viral mutation patterns, within-host diversity, substitution rate, and selection pressure in the context of patients’ clinical situations. The insights gained from our study can be instrumental in comprehending viral mutational dynamics at intrahost level and serves as a model for studying future emerging pathogens.

## Supplementary data

Supplementary data is available at the Journal’s website.

## Data availability

All of the sequences generated in this study were deposited in GISAID and are publically available.

## Appendix

### A1. iSNV Distribution

Supplementary Table 1 summarizes the distribution of iSNVs across the genome and within individual gene regions for Dataset A. The average iSNV density was 0.1559 iSNVs per kilobase per sample. Similar to the distribution of variant sites, iSNV density varied considerably across different genes, ranging from 0.0855 in gene E to 0.3282 in ORF8. However, because iSNVs can occur at different frequencies, the pattern of iSNV density is not necessarily identical to the variant site distribution discussed in the main text. Within the ORF1ab region, the distribution of iSNVs also exhibited substantial heterogeneity. NSP2 showed the highest iSNV density at 0.1959 iSNVs/kb/sample, while NSP10 had the lowest at 0.0817 iSNVs/kb/sample.

For Dataset B, the overall average iSNV density was slightly higher at 0.1659 iSNVs/kb/sample. Subset B2 exhibited a notably higher density (0.2533 iSNVs/kb/sample) compared to subset B1 (0.0784 iSNVs/kb/sample). Due to the relatively small sample size of Dataset B, the number of iSNVs identified in many genes was insufficient for reliable estimation of gene-level densities. Overall, these findings are broadly consistent with observations from previous studies [15], although specific values show some variation, likely due to differences in sample composition, sequencing depth, and variant calling parameters.

### A2. Variant Site and iSNV Distributions among Different Subgroups based on Dataset B

Recent investigations highlight discernible patterns in immune responses across various gender and age groups [39–41]. Motivated by this, we compared the variant site and iSNV distribution among different subgroups. Here, we assessed the counts of variant sites across various demographic groups, encompassing parameters like age, gender, race. In addition, we also considered infection duration and underlying health conditions such as pulmonary, immune, endocrine, and cardiac ailments. We obtained cohorts within these demographic segments and tabulated the observations for each cohort (Supplementary Table 2). We observed minimal difference in the density estimation of variant sites and unique iSNVs across different subgroups for Dataset B. Based on the student *t*-test, none of the differences in different subgroups were significant at the level of 0.05, most likely due to the small sample sizes.

**Supplementary Table 1:**
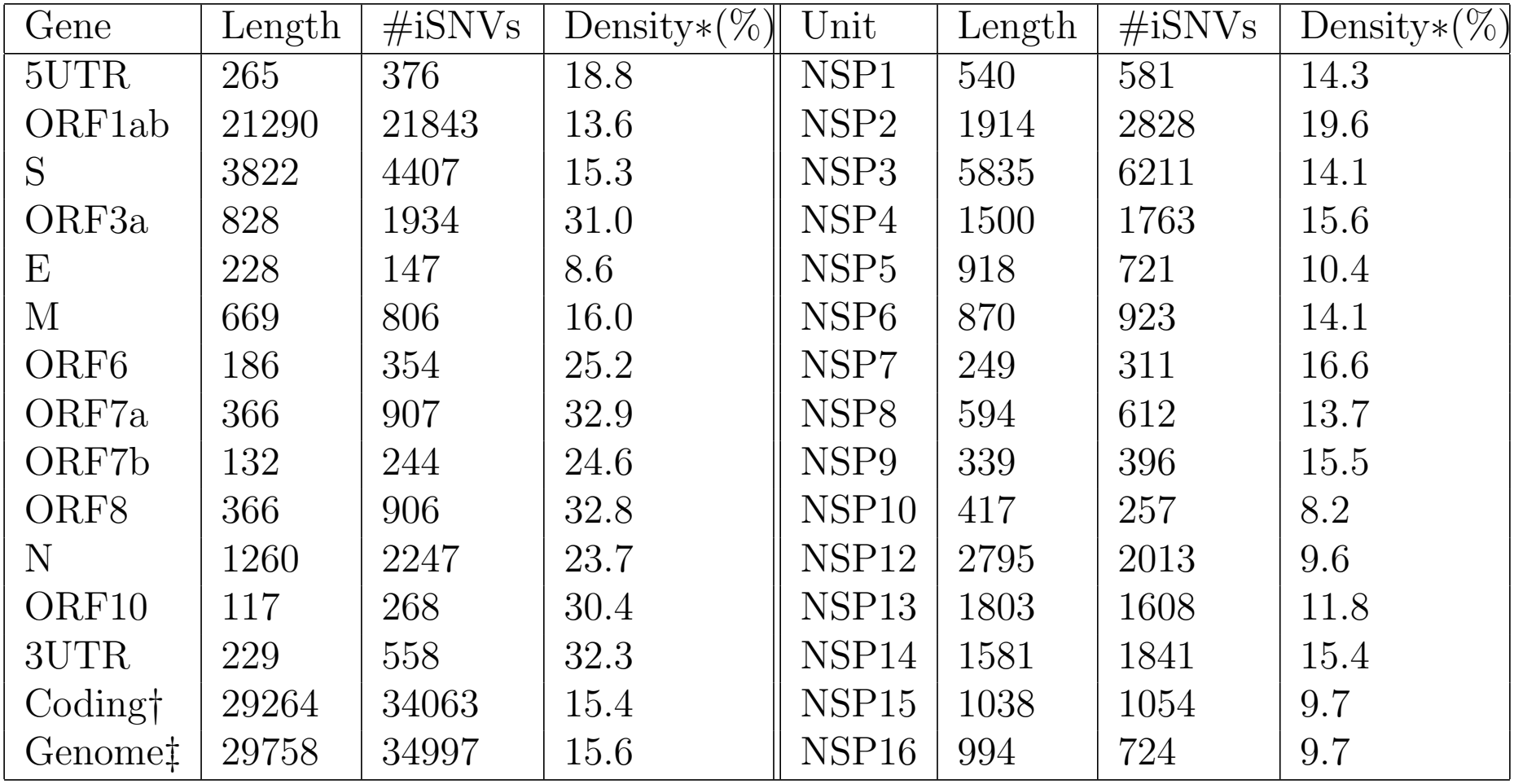
iSNV densities across different gene regions based on Dataset A. *: Density is calculated as the average number of iSNVs per sample per kb. † and ‡: see definitions in Table 2.

| Gene | Length | #iSNVs | Density*(%) | Unit | Length | #iSNVs | Density*(%) |
|---|---|---|---|---|---|---|---|
| 5UTR | 265 | 376 | 18.8 | NSP1 | 540 | 581 | 14.3 |
| ORF1ab | 21290 | 21843 | 13.6 | NSP2 | 1914 | 2828 | 19.6 |
| S | 3822 | 4407 | 15.3 | NSP3 | 5835 | 6211 | 14.1 |
| ORF3a | 828 | 1934 | 31.0 | NSP4 | 1500 | 1763 | 15.6 |
| E | 228 | 147 | 8.6 | NSP5 | 918 | 721 | 10.4 |
| M | 669 | 806 | 16.0 | NSP6 | 870 | 923 | 14.1 |
| ORF6 | 186 | 354 | 25.2 | NSP7 | 249 | 311 | 16.6 |
| ORF7a | 366 | 907 | 32.9 | NSP8 | 594 | 612 | 13.7 |
| ORF7b | 132 | 244 | 24.6 | NSP9 | 339 | 396 | 15.5 |
| ORF8 | 366 | 906 | 32.8 | NSP10 | 417 | 257 | 8.2 |
| N | 1260 | 2247 | 23.7 | NSP12 | 2795 | 2013 | 9.6 |
| ORF10 | 117 | 268 | 30.4 | NSP13 | 1803 | 1608 | 11.8 |
| 3UTR | 229 | 558 | 32.3 | NSP14 | 1581 | 1841 | 15.4 |
| Coding† | 29264 | 34063 | 15.4 | NSP15 | 1038 | 1054 | 9.7 |
| Genome‡ | 29758 | 34997 | 15.6 | NSP16 | 994 | 724 | 9.7 |

**Supplementary Table 2:** variant site and iSNV densities among different subgroups.

| Group | Sub Group | Individuals | Site Density(%) | P-Value | Variant Density (%) | P-Value |
|---|---|---|---|---|---|---|
| Age | Age < 50 | 17 | 28.1 | 0.9034 | 33.4 | 0.9465 |
|  | Age >= 50 | 22 | 29.2 | - | 34.1 | - |
| Gender | Male | 19 | 30.0 | 0.7841 | 35.0 | 0.8028 |
|  | Female | 20 | 27.5 | - | 32.6 | - |
| Ethnicity | White | 26 | 31.9 | 0.2381 | 37.7 | 0.1645 |
|  | Other | 13 | 22.4 | - | 26.0 | - |
| Infection Duration | <= 14 days | 22 | 26.6 | 0.5957 | 31.8 | 0.6350 |
|  | > 14 days | 17 | 31.5 | - | 36.4 | - |
| Pulmonary | No | 31 | 30.4 | 0.3291 | 35.6 | 0.3084 |
|  | Yes | 8 | 22.2 | - | 26.8 | - |
| Immune | No | 33 | 29.7 | 0.3225 | 35.0 | 0.2449 |
|  | Yes | 6 | 23.4 | - | 27.3 | - |
| Endocrine | No | 23 | 26.3 | 0.6420 | 31.4 | 0.6494 |
|  | Yes | 16 | 30.4 | - | 35.5 | - |
| Cardiac | No | 17 | 29.0 | 0.9404 | 33.8 | 0.9930 |
|  | Yes | 22 | 28.3 | - | 33.8 | - |

### A3. Genetic Diversity over Time

**Supplementary Figure 1:**
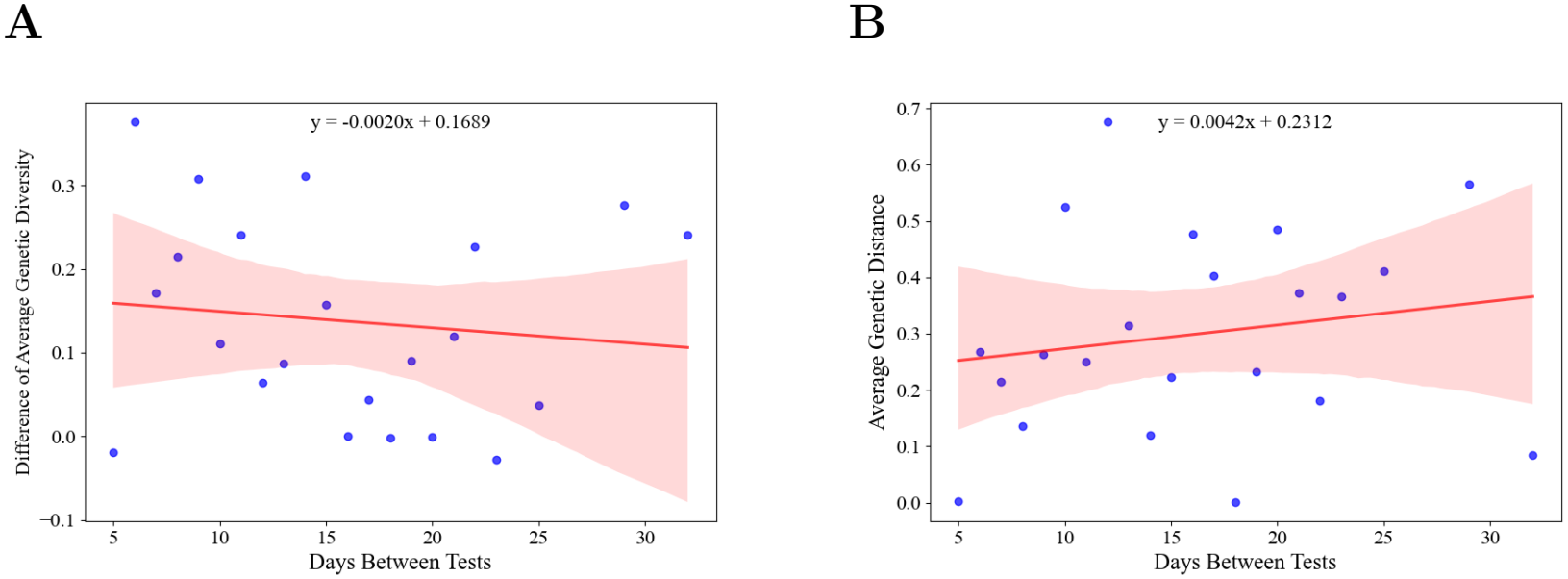
Genetic diversity and genetic distance over time for samples in Dataset B. (A) The difference of the average genetic diversity among the paired samples over time. (B) Genetic distance between paired samples over time. For both sub figures, paired samples with the same number of days apart were grouped together and their average were taken.

### A4. intrahost Mutation Dynamics among Different Groups

We also examined the mutation dynamics among different subgroups based on demographics (age, gender, ethnicity) or combined medical conditions. All the subgroups also showed increased number of variants (total number of added and removed variants) over time. However, no significant differences in accumulation rates were found among different subgroups based on linear regression (Supplementary Figure 2).

**Supplementary Figure 2:**
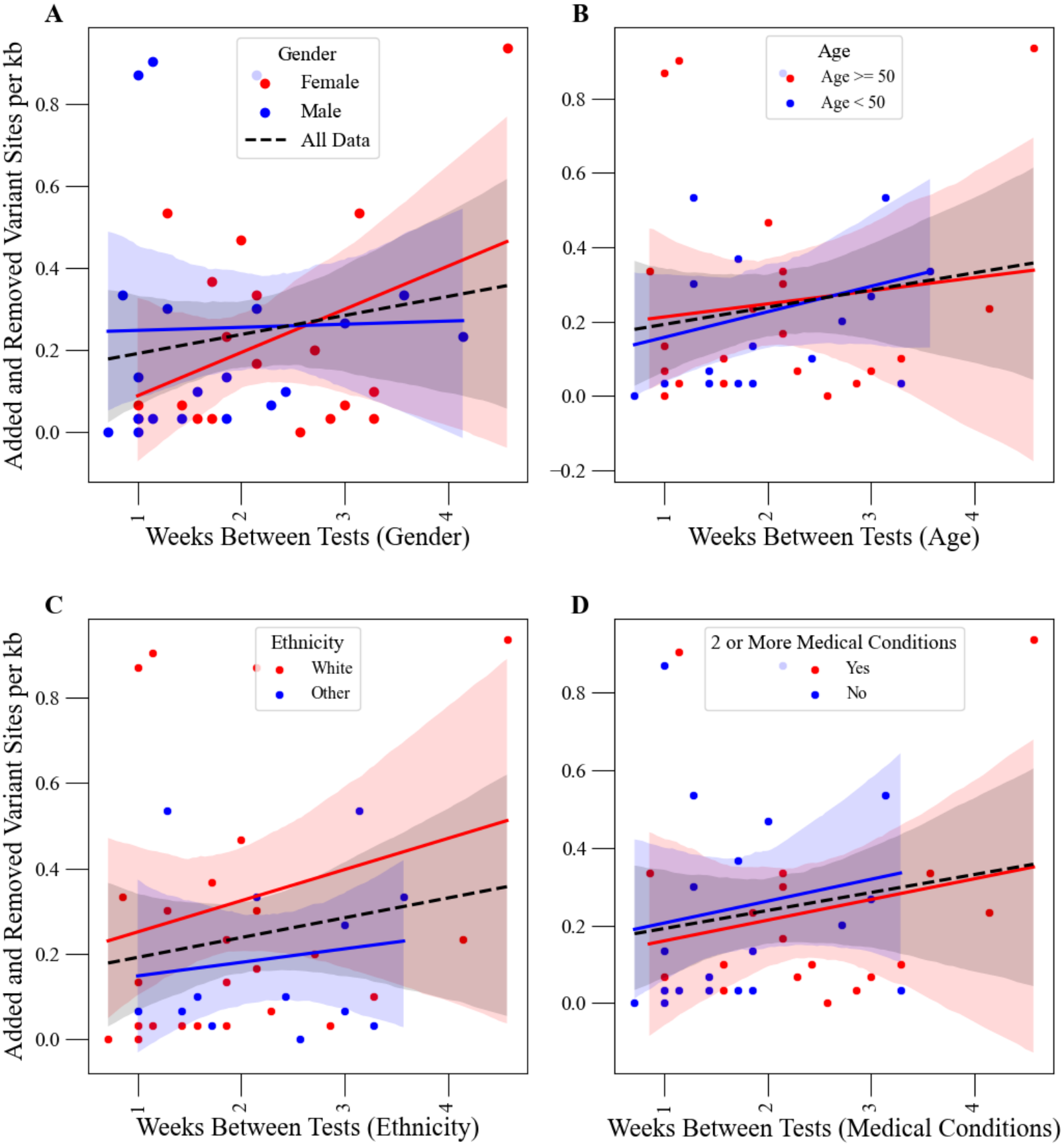
Variant site accumulation over time among different subgroups.

### A5. Global Prevalence of Most Common Local iSNVs

**Supplementary Figure 3:**
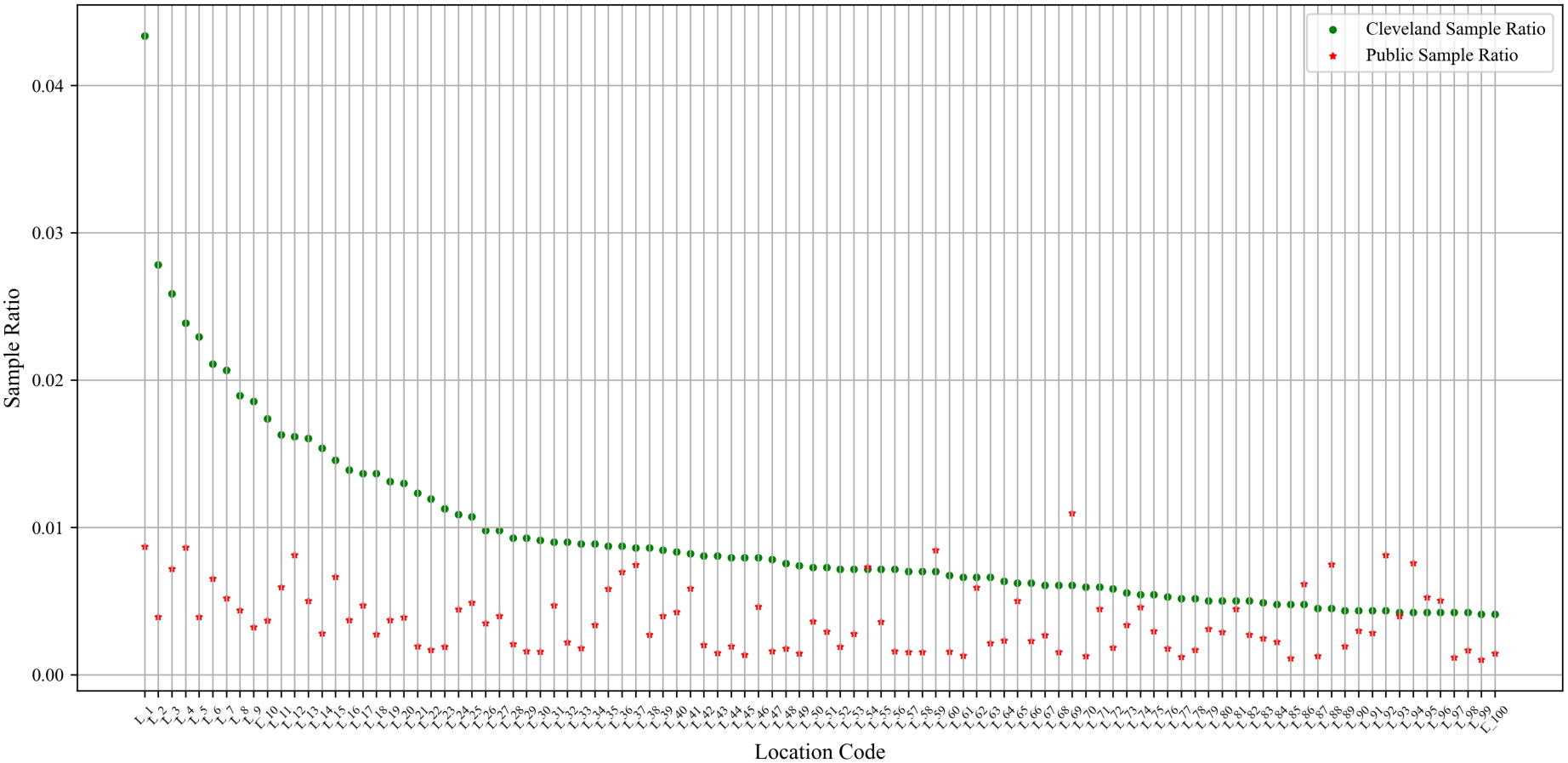
The top 100 most common iSNVs (green dots) based on their population frequencies in the local dataset (Dataset A) and their corresponding global population frequencies (red stars) in the National Genomics Data Center (NGDC) public database.

